# Deletions of *pfhrp2/3* exon 2 affect intronic and flanking regions in rural and urban malaria endemic areas in Centre Cameroon region

**DOI:** 10.64898/2026.12.22.26371231

**Authors:** Jimmy Loic Takendong Keumo, Belta Atabonglefac Fotabong, Honore Awanakam Awanakam, Alexandria J.R. Harrott, Raymond Ngomdjum Tabue, Livo Forgu Esemu, Rosette Megnekou, Philomina Gwanmesia, Francine Ntoumi, Leonard Nkah Numfor, Veronique Beng Penlap, Wilfred Fon Mbacham, Rose Gana Leke, Stephen Mbigha Ghogomu, Lawrence Ayong, Lucas Amenga-Etego, Jude Daiga Bigoga, William L. Hamilton, Francis Zeukeng

**Affiliations:** The Biotechnology Centre (BTC), University of Yaounde 1, Yaounde, Cameroon; Department of Biochemistry, Faculty of Sciences, University of Yaounde 1, Yaounde, Cameroon; Institute of Medical Research and Medicinal Plant Studies (IMPM), Ministry of Scientific Research and Innovation, Yaounde, Cameroon; Department of Biochemistry and Molecular Biology, Faculty of Science, University of Buea, Buea, Cameroon; Milner Centre for Evolution, University of Bath Department of Life Sciences, Bath, England, BA2 7AZ, UK; Vector Control Unit, National Malaria Control Program (NMCP), Yaounde, Cameroon; Department of Animal Biology and Physiology, Faculty of Sciences, University of Yaounde I, Yaounde, Cameroon; Fondation Congolaise pour la Recherche Medicale, Brazzaville, Congo; Centre Pasteur du Cameroun, Yaounde, Cameroon; West African Centre for Cell Biology of Infectious Pathogens (WACCBIP), College of Basic and Applied Sciences, University of Ghana, Ghana; Department of Medicine, University of Cambridge, Cambridge Biomedical Campus, Hills Road, Cambridge CB2 0QQ, United Kingdom; Cambridge University Hospitals NHS Foundation Trust, Cambridge Biomedical Campus, Hills Road, Cambridge CB2 0QQ, United Kingdom; Parasites and Microbes Programme, Wellcome Sanger Institute, Wellcome Trust Genome Campus, Hinxton CB10 1RQ, United Kingdom

**Keywords:** *Plasmodium falciparum*, HRP-based RDT, Histidine-rich protein genes, structural genomic variation, Cameroon

## Abstract

**Background:** Histidine-rich protein-based rapid diagnostic tests remain the frontline method for routine malaria diagnosis in Cameroon, although genetic variation in the *pfhrp2* and *pfhrp3* genes targeted by these tests can lead to false negative results. This study explored deletions of *pfhrp2/3* exon 2 genes and its expansion to intronic and flanking regions in rural and urban malaria endemic areas in Centre Cameroon region.

**Methods:** A total of 1,846 participants were enrolled between 2023-2025 during various cross-sectional surveys in urban Yaounde HDs and rural communities of Monatele HD and Mfou HD. Malaria diagnosis was achieved by HRP-based RDT and microscopy, with the integrity of *Plasmodium sp.* gDNA confirmed by genotyping of *18SrRNA*, *pfmsp2* and *pfcsp* genes.

**Results:** Twenty-five validated RDT-/Microscopy+ samples were subjected to structural analysis of *pfhrp2/3* gene deletions following WHO-recommended protocols. HRP2-based RDTs showed the highest positivity rates among the diagnostic methods across all sites. Malaria prevalence varied significantly between urban and rural localities, with urban Yaounde HDs recording the lowest prevalence (22.61%; 173/765) and rural Monatele showing the highest (29.58%; 84/284). The prevalence declined substantially over time in rural Mfou communities between 2023 (34.61%; 181/523) and 2025 (23.35%; 64/274). *Pfhrp2* and *pfhrp3* dual deletions showed an overall prevalence of 3.39% (range across study sites: 2.31-4.42%), with a different distribution pattern between urban and rural localities in Centre Cameroon region. The deletion frequencies correlated with higher malaria prevalence and lower parasite densities in rural communities. Exon 1-2 deletions for both genes occurred at different frequencies across sites (1.19-2.89% for *pfhrp2*; 0-2.38% for *pfhrp3*). Deletions extended beyond exon 2 into intronic and flanking loci, including *pfhrp2* Mal7P1.230 and Mal7P1.228 (1.56-3.87%) and *pfhrp3* Mal13P1.475 and Mal13P1.485 (1.56-4.42%), suggesting progressive structural loss of the *pfhrp2* and *pfhrp3* genomic regions in the study sites.

**Conclusion:** Overall, dual *pfhrp2*/*pfhrp3* deletion prevalence remains below the recommended WHO intervention threshold in Centre Cameroon region. HRP-based RDTs remain broadly reliable, but the presence of deletions in both urban and rural settings support the need for continuous surveillance and targeted follow-up in high-transmission health districts across the country.

## INTRODUCTION

Malaria remains a major global health threat, with Cameroon ranking among the eleven high-burden and high-impact countries, accounting for an estimated 2.1% of global malaria cases in 2024 [1]. Current successes in malaria control have relied on appropriate case management within endemic settings, which requires early and accurate diagnosis and efficient deployment of vector control tools [2,3]. Routine malaria diagnosis in endemic communities is primarily performed by microscopy, although microscopy reading of thin and thick blood films is limited in rural and peri-urban settings due to inadequate equipment, unreliable electricity and power suppliers, and insufficiency of trained and qualified personnel [4–6]. Malaria rapid diagnostic tests (RDTs) offer rapid, on-site and accurate detection of febrile cases without specialized and sophisticated infrastructure [3,4]. Malaria RDTs are implemented in all endemic settings, from busy urban clinics to remote village communities, where they are performed by trained health workers and local community helpers who are integrated into the care system to ensure that people in hard to reach areas receive timely testing. In Cameroon, community health workers play a key role in malaria diagnosis as many rural populations have limited access to formal health facilities [7]. National diagnostic policy reserves microscopy for Category 1 to 5 health facilities, which account for only 19.1% of all health facilities in the country, so that malaria diagnosis in Category 6 facilities, where most patients are seen, relies systematically on RDTs [8]. For instance, a community-based approach study in Bare-Bakem has been shown to improve malaria detection in rural settings where community helpers routinely screen and treat febrile children and adults using RDTs [9]. A similar RDT-based study in Ethiopia has reported that routine diagnosis of malaria by health extension workers during home visits and village level case management greatly improved malaria detection in remote communities [10,11]. Current malaria RDTs mainly detect *Plasmodium falciparum* parasites through integrated monoclonal antibodies targeting *Plasmodium* histidine-rich protein 2 (HRP2)[4], lactate dehydrogenase (LDH)[12,13], or aldolase [14,15]. HRP2 antigen is abundantly expressed across all *P. falciparum* blood stages, especially merozoites, and constitutes the most sensitive and specific target for *Plasmodium-detecting* RDTs [16,17]. Histidine-rich protein 3 (HRP3), a structural homologue to HRP2, may cross-react at high parasite densities, reinforcing the detection rate of HRP2-based RDTs and its deployment in most endemic areas [18,19]. WHO recorded 3.1 billion malaria RDTs sold globally between 2010 and 2020, with 81% used in sub-Saharan Africa [20]. Although HRP2-based RDTs historically performed comparably to high-quality microscopy, recent studies have shown variable sensitivity across endemic settings. Across sub-Saharan Africa, diagnostic accuracy varies with localized transmission dynamics and low parasite densities, and false-negative results driven by *pfhrp2/3* gene deletions have been reported in several endemic settings [21–24]. Consequently, these regional performance disparities undermine routine surveillance and complicate clinical case management in high-burden and low-transmission zones alike.

Genetic variants in *pfhrp2* and *pfhrp3* genes, including partial or complete deletions, have led to false-negative results in many endemic regions [25–28]. The *pfhrp2/3*-deleted parasites were first reported in the Peruvian Amazon in 2010 [25] and have so far been documented across Africa and other regions, with prevalence varying widely between endemic communities [27,29–31]. Deletions in *pfhrp2/3* genes result in absent or truncated HRP2/3 proteins, reducing diagnostic reliability and complicating malaria case management [32]. The 2024 WHO guidelines urges regions with suspected or confirmed *pfhrp2/3* genes deletions to undertake community based baseline cross-sectional surveys in endemic health facilities to quantify the prevalence and distribution of these mutations and determine whether they exceed the 5% action threshold, above which national malaria control programs should consider revising their diagnostic policy with consideration of replacing HRP2 based RDTs with other rapid diagnostic-based tools [33,34]. In case HRP2-based RDTs must be replaced, WHO recommends switching to pLDH-based RDTs, including Pf-pLDH that detects only *P. falciparum* and pan-pLDH that targets all human *Plasmodium* species, as the primary diagnostic tools. Combination RDTs detecting both Pf-pLDH and pan-pLDH are also recommended, and microscopy may complement these tests where feasible, while molecular methods such as PCR or LAMP are reserved for surveillance and confirmation of *pfhrp2/3* gene deletions [34].

The *pfhrp2* gene on chromosome 8 and the *pfhrp3* gene on chromosome 13 share a highly conserved genomic organization, each consisting of a signal peptide encoding Exon 1, a short intron, and a repeat rich Exon2 that encodes the histidine rich epitopes targeted by HRP2 based RDTs. Exon2 contains multiple histidine rich repeat motifs that form the principal antigenic determinants recognized by monoclonal antibodies used in HRP2 detecting RDTs [35–37]. Both *pfhrp2* and *pfhrp3* genes are encompassed within conserved chromosomal neighbourhoods, with the *pfhrp2* gene flanked by Mal7P1.230 and Mal7P1.228, and the *pfhrp3* gene flanked by Mal13P1.475 and Mal13P1.485 [38]. The flanking regions are essential for maintaining locus stability and are frequently used as molecular markers to confirm complete gene deletions and distinguish them from partial or structural rearrangements [22,39]. Recent studies suggest that recombination events, chromosomal breakpoints, and structural variations involving *pfhrp2* and *pfhrp3* flanking regions contribute to the emergence of *pfhrp2/3* gene deletions, with subsequent diagnostic escape of *P. falciparum* parasites by RDTs [40,41]. Detailed mapping of exon–intron boundaries and adjacent flanking regions is essential for accurate characterization of deletion patterns and understanding of the genomic mechanisms underlying *pfhrp2/3* gene loss.

Recent studies from Cameroon showed that HRP2 based RDTs failed to detect about 12% of malaria infections that were confirmed by PCR [42]. However, the overall national prevalence of *pfhrp2* and *pfhrp3* gene deletions in the country remains below the critical threshold, which still supports the continued use of HRP2 based RDTs for routine malaria diagnosis [43]. Worldwide HRP2/3-RDTs based investigations mainly focus on exon2, the coding region of *pfhrp2 and pfhrp3* genes, while overlooking intronic and flanking regions that may influence gene expression and structural stability. Flanking regions for both genes contain critical regulatory elements, including promoters, enhancers, silencers, and termination signals [23,44]. Such elements modulate transcription initiation, chromatin structure, alternative splicing, and transcription factor binding [45]. Indeed, disruptions or polymorphisms within flanking domains, as observed in the *Transcription Factor 7-Like 2* (*TCF7L2*) gene in relation to diabetes and schizophrenia[46], underscore the functional importance of these non-coding regions. Despite this, little is known about how deletions affecting *pfhrp2/3* exon2 may extend into intronic and flanking regions in *P. falciparum* isolates. Understanding whether partial exon2 deletions expand into adjacent regulatory regions is essential to reinforce our understanding of mechanisms of *pfhrp2/3* non-expression and diagnostic escape. This study reports the distribution and prevalence of *pfhrp2* and *pfhrp3* gene deletions in *P. falciparum* isolates from the Centre Region of Cameroon, and it investigates whether partial exon2 deletions extend into intronic and flanking regions, potentially leading to complete gene loss and altered genomic structure.

## MATERIALS AND METHODS

### Study population and design

Various cross sectional surveys were conducted between 2023 and 2025 across the Centre Region of Cameroon, targeting urban populations in the Yaounde subdivisions and rural communities in the Mfou and Monatele health districts (HDs). Sampling was carried out in 2023, before the national rollout of the RTS, S/AS01 malaria vaccine in 2024, and again in 2025, one year after vaccine introduction in the Mfou HD. Malaria transmission is endemic in Yaounde HDs and Monatele HD, and hyperendemic in Mfou HD, with *P. falciparum* being the dominant parasite in all sites [47]. The Yaounde subdivisions and the Monatele HD served as non vaccinated comparison sites, sampled in 2023 and 2025 respectively, while the Mfou HD represented the vaccinated site, with surveys conducted both before (2023) and after (2025) vaccine implementation. Site-specific characteristics are provided in Table 1. Hospital-based sampling targeting febrile participants was conducted across five urban health facilities located in the Yaounde subdivisions, including the Marie Reine d’Etoudi Catholic Medical Centre in Yaounde 1 HD, the Cite-Verte district hospital in Yaounde 2 HD, the Ahala district medical centre in Yaounde 3 HD, the Odza district hospital in Yaounde 4 HD, and the Nkolbisson district hospital in Yaounde 7 HD. Community-based sampling targeting asymptomatic and febrile participants was conducted across nine rural villages within the Mfou HD, including Lobe, Ndangueng I, Ndangueng II, Nkassomo and Vian in 2023 before the RTS,S/AS01 malaria vaccine rollout; and in Kamba I, Messeng, Nkilzok I and Nkilzok II in 2025, two years after the malaria vaccine rollout. Lastly, four rural villages, including Ngomo, Nkog-Edzen, Nkol-Tomo and Nkol-Kosse, were sampled in 2025 in the Monatele HD, another non-vaccinated site. A total of 1,846 participants were enrolled in the study, and each participant was tested using a multi-step differential diagnostic approach to improve accuracy. Individuals were first screened with HRP2-based rapid diagnostic tests (HRP2-RDTs) to quickly identify possible malaria infections and initiate treatment. Microscopy was then performed to visually confirm the presence of parasites in thin and thick blood smears. All samples were later analysed using nested PCR targeting the *18S rRNA* gene, a highly sensitive molecular method capable of detecting low-density infections that may be missed by RDTs or microscopy diagnoses. This combined diagnostic algorithm helped to reliably assess malaria infection status among the populations and identify cases potentially linked to *pfhrp2/3* gene deletions (Figure 1).

**Figure 1.**
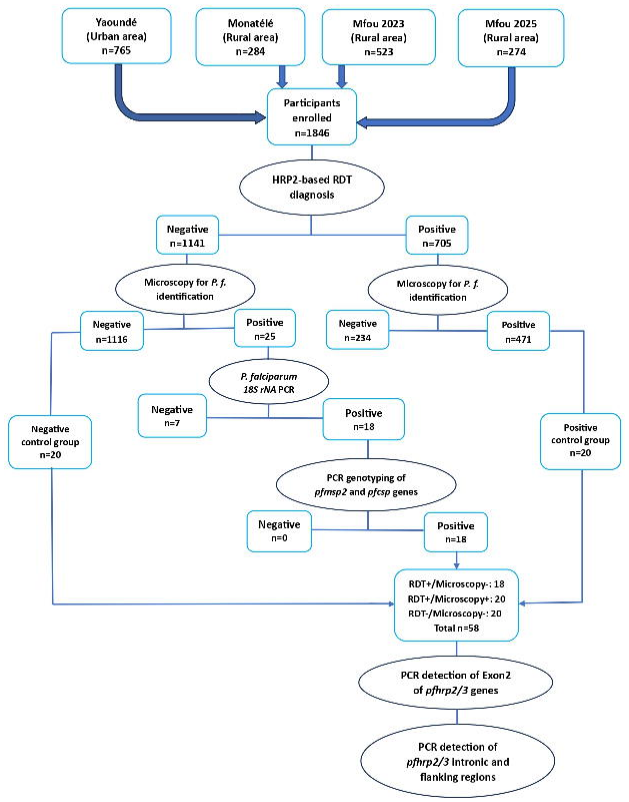
Flow-chart of samples from collection until *Pfhrp2* and *Pfhrp3* gene deletion analysis

**Table 1.** Sample distribution across the study sites in the Centre region of Cameroon.

| **Study Area** | **Study site** | **Health district (HD)** | **Urbanization station** | **Year of sampling** | **Estimated population\*** | **Survey type** | **Malaria vaccination status (RTS, S/AS01)** | **HRP2-based RDT** | **Total sample collected** |
|---|---|---|---|---|---|---|---|---|---|
| Yaounde (N=765) | MRE Catholic Med. Centre | Yaounde 1 | Urban | 2023 | 471,312 | Hospital-based | No | Yes | 157 |
|  | Cite-Verte district hospital | Yaounde 2 | Urban | 2023 | 284,594 | Hospital-based | No | Yes | 160 |
|  | Ahala District Med. Centre | Yaounde 3 | Urban | 2023 | 743,768 | Hospital-based | No | Yes | 175 |
|  | Odza District Hospital | Yaounde 4 | Urban | 2023 | 407,652 | Hospital-based | No | Yes | 218 |
|  | Nkolbisson district hospital | Yaounde 7 | Urban | 2023 | 440,264 | Hospital-based | No | Yes | 55 |
| Mfou-2023 (N=523) | Lobe | Mfou HD | Rural | 2023 | 445 | Community-based | No | Yes | 126 |
|  | Ndangueng I | Mfou HD | Rural | 2023 | 700 | Community-based | No | Yes | 101 |
|  | Ndangueng II | Mfou HD | Rural | 2023 | 250 | Community-based | No | Yes | 113 |
|  | Nkassomo | Mfou HD | Rural | 2023 | 550 | Community-based | No | Yes | 92 |
|  | Vian | Mfou HD | Rural | 2023 | 205 | Community-based | No | Yes | 91 |
| Mfou-2025 (N=274) | Kamba I | Mfou HD | Rural | 2025 | 575 | Community-based | Yes (2024) | Yes | 93 |
|  | Messeng | Mfou HD | Rural | 2025 | 460 | Community-based | Yes (2024) | Yes | 45 |
|  | Nkilzok I | Mfou HD | Rural | 2025 | 700 | Community-based | Yes (2024) | Yes | 61 |
|  | Nkilzok II | Mfou HD | Rural | 2025 | 1,550 | Community-based | Yes (2024) | Yes | 75 |
| Monatélé (N=284) | Ngomo | Monatele HD | Rural | 2025 | 740 | Community-based | No | Yes | 84 |
|  | Nkog-Edzen | Monatele HD | Rural | 2025 | 1,810 | Community-based | No | Yes | 43 |
|  | Nkol-Tomo | Monatele HD | Rural | 2025 | 900 | Community-based | No | Yes | 77 |
|  | Nkol-Kosse | Monatele HD | Rural | 2025 | 1,980 | Community-based | No | Yes | 80 |
| Total |  |  |  |  |  |  |  |  | 1846 |

\* Reference data were compiled from the results by administrative unit of the 3rd RGPH[48]. Estimates of the current population correspond to projections calculated of the average annual regional population growth rates applied to urban, semi-urban, and rural areas in the Centre Region (4.5% in Yaounde, 2.5% in Monatele, and 3.0% in Mfou), in line with the assessments of the Communal Development Plans (PCD) for Yaounde[49], Monatele[50], and Mfou[51] and the National Institute of Statistics of Cameroon[52].

### Blood sample collection and malaria diagnosis

Venous blood samples were collected from each participant in 10ml sterile disposable syringes and stored in EDTA tubes with portions used to perform rapid diagnostic testing, thick and thin smears for parasite detection and quantification using recommended protocols [53], haemoglobin level and haematocrit measurement using rapid testing strips ((URIT PH-01 URIT Medical Electronic Co., Guilin), and to secure dried blood spots (DBS) on Whatman Grade 3 filter paper (GE Healthcare UK Ltd., Buckinghamshire, UK; Cat No. 1003-125) for molecular assays using standard protocols. The remaining blood portion was centrifuged at high speed for 10mins and the plasma was secured in 2 mL cryotubes and stored at -20°C for downstream assays. Briefly, 5μL whole blood specimens were spotted on HRP2-based SD BIOLINE RDT cassettes (SD BIOLINE Ag Pf/Pan) as a first-line malaria diagnostic tool following the manufacturer’s operational protocol (Standard Diagnostics Inc., Republic of Korea, Lot No 05FDF001B). Rapid diagnostic testing guided all patient treatment regimens, as they target *P. falciparum* HRP-2 protein and the *Plasmodium lactate dehydrogenase* (pLDH) common to the asexual stage of all *Plasmodium* species, in a *P. falciparum*/pan detection fashion. Discrepancies between rapid diagnostic testing and microscopy were re-evaluated with SD BIOLINE RDTs, following a validation step with a second HRP2-based RDT from Abbott Diagnostics (Abbott Diagnostics Inc., Republic of Korea, Ref No 05FK60) in accordance with the manufacturer’s operational protocol. RDT-negative and microscopy-positive (RDT-/Mic+) and *18S rRNA* PCR-confirmed *P. falciparum* samples were sorted for *pfhrp2/3* gene deletion analysis along with selected control samples (RDT-negative/microscopy-negative or RDT-/Mic- and RDT-positive/microscopy-positive or RDT+/Mic+).

### *Plasmodium* species detection and genomic integrity analysis

Total gDNA was isolated from DBS samples using the QIAmp DNA Investigator Kit (QIAGEN, Hilden, Germany, Ref No 56505) following the manufacturer’s handbook protocol for Dried Blood Spot. *Plasmodium* species detection was achieved in a nested PCR fashion targeting the *Plasmodium 18SrRNA* homologous gene with species-specific detection primers[54,55]. *Plasmodium* genomic DNA integrity was further assessed in *18srRNA*-positive samples through genotyping of *pfmsp2* and *pfcsp* genes in a multiplex fashion to validate its stability and suitability for *pfhrp2/3* gene deletion analysis, as described previously[55,56]. All non-*falciparum* mono-infections, including *P. ovale* and *P. malariae*, were excluded from downstream analyses. However, mixed infections containing *P. falciparum* alongside a non-*falciparum* species (*P. falciparum*+*P. ovale* or *P. falciparum*+*P. malariae*) with suspected *pfhrp2/3* deletions were retained due to the presence of *P. falciparum*, and only *P. falciparum* RDT-negative and microscopy-positive (RDT-/Mic+) samples exhibiting the presence of the three targets *pf18SrRNA*, *pfmsp2,* and *pfcsp* were used for *pfhrp2/3* gene deletion analysis.

### Genotyping of *pfhrp2* and *pfhrp3* genes and deletion analysis

Recommended WHO standard protocols were employed on 18 RDT-/Mic+ samples and selected control samples (20 RDT+/Mic+ and 20 RDT-/Mic- samples) with reference *P. falciparum* laboratory strains (3D7 and Dd2) to investigate the genetic basis of *pfhrp2/3* gene deletions and correlation with negative RDT samples. All *pfhrp2* and *pfhrp3* genomic regions were screened in independent PCR protocols targeting exon2, the region between exon 1 and exon 2 (exon 1-2), and the flanking regions using WHO-recommended protocols with modifications [25,39].

A semi-nested PCR was performed for independent amplification of *pfhrp2* and *pfhrp3* exon 2 regions. Briefly, for Nest 1, a 20 µL total reaction mix was prepared containing 2X KAPA HiFi HotStart ReadyMix (Roche Diagnostics; Cat. No. KM2602), 10 µM each of the forward and reverse primers (Pfhrp2-F1/R1 for *pfhrp2* and Pfhrp3-F1/R1 for *pfhrp3*), 20 ng/µL of genomic DNA template, and nuclease-free water. The Nest 2 reaction mix was prepared with an identical composition, except the reverse primers were replaced with Pfhrp2-R2 and Pfhrp3-R2 for the respective target genes. Both Nest 1 and Nest 2 PCR amplifications were conducted under identical thermal cycling conditions including an initial denaturation at 94 °C for 10 min, followed by 42 cycles of denaturation at 94 °C for 50 s, primer annealing at 48 °C for 1 min, and extension at 72 °C for 1 min, with a final extension step at 72 °C for 5 min.

Amplification of *pfhrp2* exon1-2 and the MAL7P1-230_Up and MAL7P1-228_Dw flanking regions was achieved independently in a 20 µl master mix solution containing the 2X KAPA HiFi HotStart ReadyMix (Roche Diagnostics; Cat. No. KM2602), 10mM of each primer, 40ng/ul gDNA template, and nuclease-free water. *Pfhrp3-specific* regions including *pfhrp3* exon1-2, MAL13P1-475_Up and MAL13P1-485_Dw were amplified under similar conditions using the following cycling parameters: an initial denaturation of 3 min at 95 °C, followed by 30 cycles of 20 s denaturation at 98 °C, 15 s annealing at 60 °C and 1 min extension at 72 °C, with a final extension of 5 min at 72 °C. Quality control measures employed *P. falciparum* laboratory reference strains 3D7 (wild-type, no *pfhrp2/3* deletions) and Dd2 (*pfhrp2* deleted reference strain) for validation of detected genomic deletions in *pfhrp2/3* genes (Figure 2). Amplicons were visualized on a 1.5% agarose gel stained with a 1x SYBR Safe DNA Gel Stain (Invitrogen, Thermo Fisher Scientific, Ref. S33102) using a 1kb Plus DNA Ladder (Invitrogen, Thermo Fisher Scientific, Ref. 10787018). Molecular mapping of DNA bands as they appeared on the agarose gel was comparatively achieved between the discordant samples (RDT-/Mic+) and the control groups (RDT+/Mic+ and RDT-/Mic-) randomly selected among *P. falciparum-confirmed* samples to accurately detect monogenic structural variations and the targeted double deletions of *pfhrp2/3* exon2 that simultaneously link to false negative RDT results. Figure 2 presents the electropherogram illustrating the pattern of deletions across all regions of the *pfhrp2* and *pfhrp3* genes in randomly selected discordant (RDT–/Mic+) and control (RDT+/Mic+) samples.

**Figure 2:**
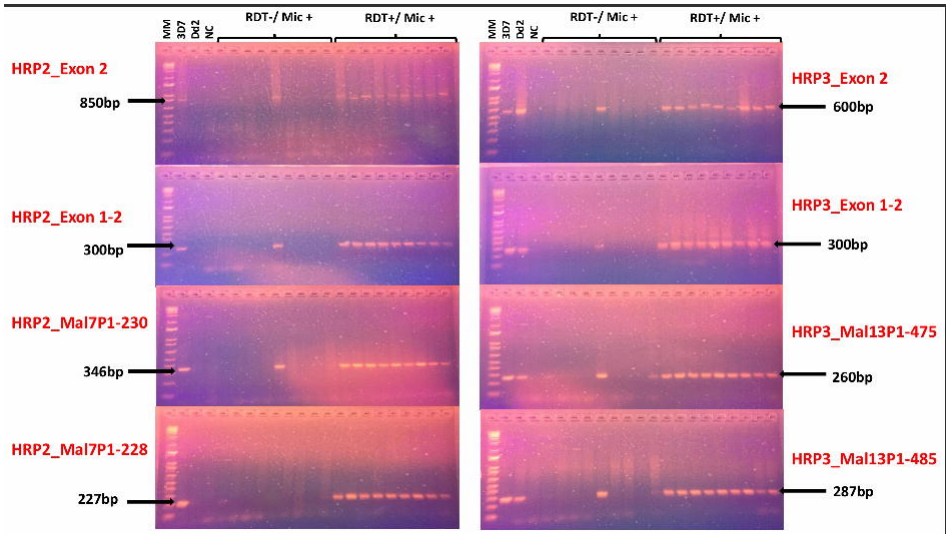
Electropherogram illustrating the pattern of deletions across all regions of the *pfhrp2* and *pfhrp3* genes in randomly selected discordant (RDT–/Mic+) and control (RDT+/Mic+) samples.

### Statistical analysis

All data were recorded and curated in a Microsoft Excel worksheet, with statistical analysis performed using R software (version 4.5.2; R Core Team, Vienna, Austria) and GraphPad Prism (version 9.0.0; GraphPad Software, San Diego, CA, USA). The difference between means was determined using the Wilcoxon rank sum test, and proportions were compared using Pearson’s chi-squared test or Fisher’s exact test where expected counts were small. Associations between exon 2 deletions and deletions in the intronic and flanking regions were assessed by univariate logistic regression with Firth’s penalization, which was used to account for the small number of events and for quasi-complete separation. The threshold for statistical significance was set at P≤0.05. Genomic deletion was defined as the absence of amplification of the *pfhrp2/pfhrp3* genomic region in *pf18SrRNA-positive* samples, with successful amplification of two control loci, *pfmsp2* and *pfcsp*. The deletion prevalence corresponded to the number of confirmed *pfhrp2/3* deletions over the total number of *P. falciparum*-positive samples in each locality.

## RESULTS

### Participant characteristics and malaria distribution across the sites

The overall 1,846 participants involved in the study exhibited a comparable heterogeneous distribution across the study sites, with no significant variations in gender ratio (p=0.111). Variations between urban and rural demographic profiles across the sites exhibited a significant shift in age structure (p < 0.0001), with urban Yaounde carrying the highest proportions of children under five years (31.4%) and of young adults aged 15–24 years (21.4%). In contrast, rural Monatele and Mfou were dominated by adults aged over 50 years, with proportionally fewer young children (Table 2). The over-representation of young children and young adults in urban Yaounde is consistent with patterns of acute febrile illness, care-seeking behavior and healthcare utilization. The mean axillary temperature varied significantly (p < 0.0001) between the urban hospital-based site (Yaounde) and the rural community-based sites (Monatele and Mfou), where participants had significantly carried the highest proportions of fever (p < 0.0001). Despite targeting febrile and asymptomatic patients during hospital-based campaigns in urban sites of Yaounde, fever prevalence was highest in Mfou-2025 (38.3%), intermediate in Yaounde (29.9%) and Monatele (22.5%), and lowest in Mfou-2023 (14.9%). Similarly, hemoglobin distribution was highest in Mfou during the 2023 (12.81±1.78g/dl) campaign, with significant variations between the study sites (p < 0.0001). Anemia prevalence mirrored this pattern, with significantly greater prevalence in rural communities of Monatélé (66.9%) and Mfou in 2025 (67.9%). In contrast, the prevalence of anaemia was much lower in urban Yaounde (20.1%) and in Mfou in 2023 (24.1%). Malaria prevention coverage using insecticide-treated nets (ITNs) were higher across all sites (54.01-67.84% average coverage) with significantly disproportionate distribution between urban and rural settings (p < 0.0001); with urban populations exhibiting the highest ITNs coverage (Table 2).

**Table 2.**
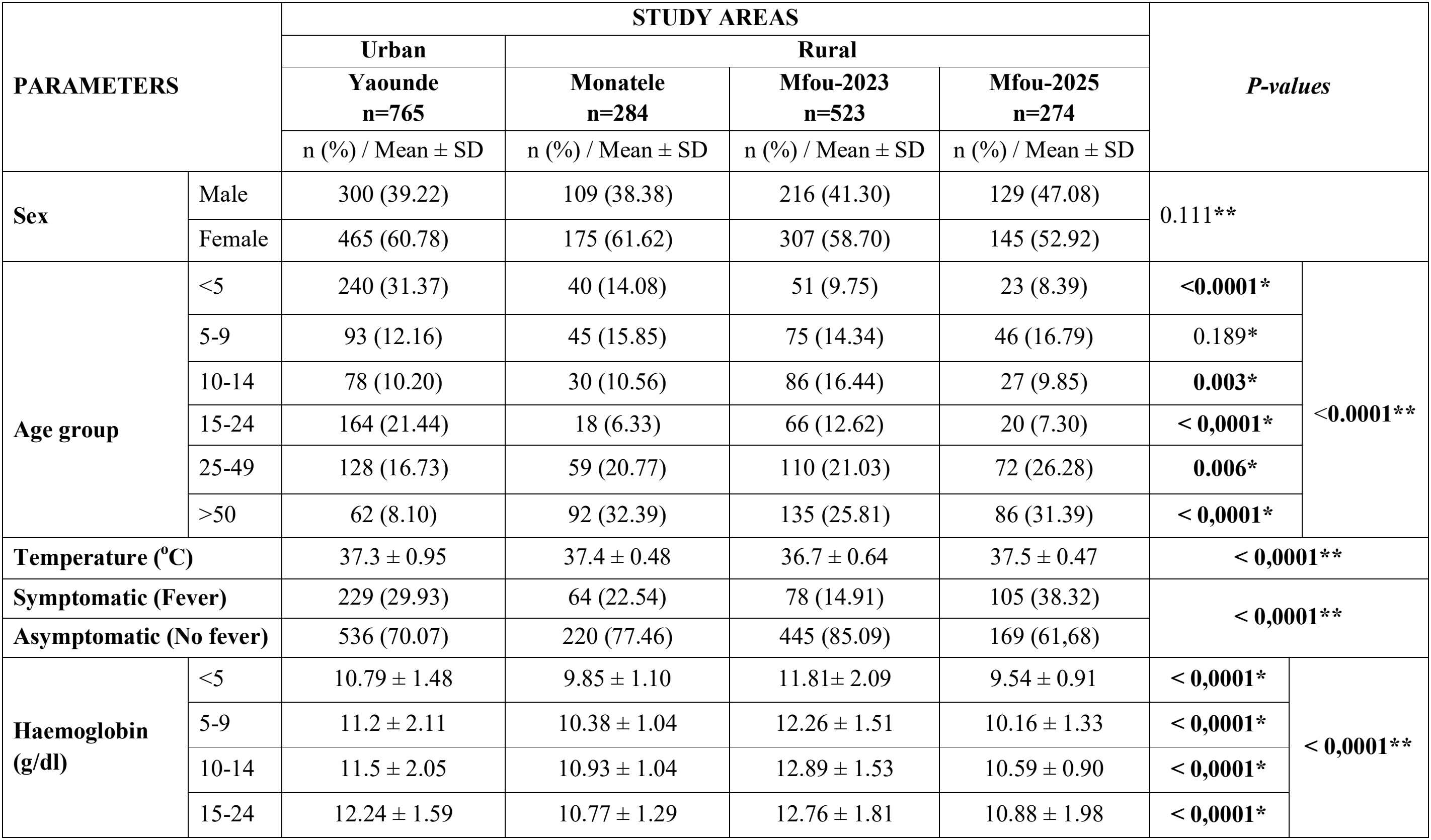
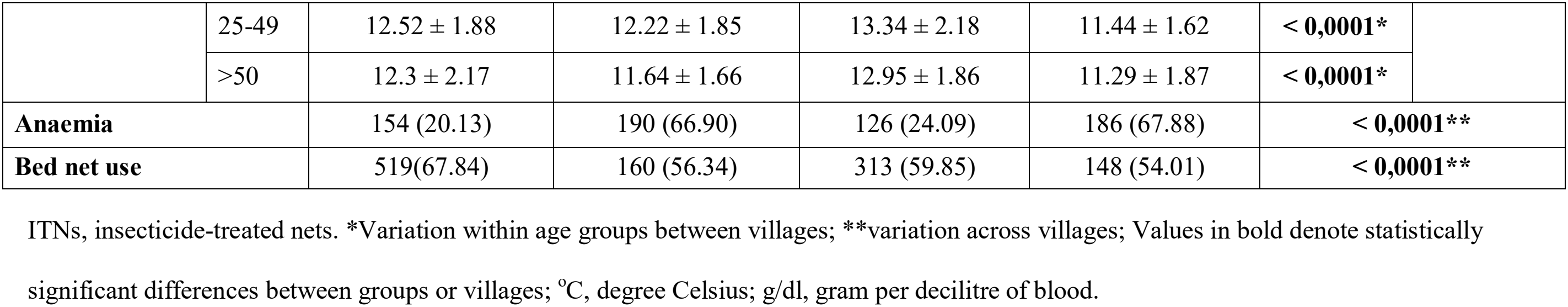
Sociodemographic characteristics of participants across the study areas.

| **PARAMETERS** |  | **STUDY AREAS** |  |  |  | ***P-values*** |  |
|  |  | **Urban** | **Rural** |  |  |  |  |
|  |  | **Yaounde<br>n=765** | **Monatele<br>n=284** | **Mfou-2023<br>n=523** | **Mfou-2025<br>n=274** |  |  |
|  |  | n (%) / Mean ± SD | n (%) / Mean ± SD | n (%) / Mean ± SD | n (%) / Mean ± SD |  |  |
|---|---|---|---|---|---|---|---|
| **Sex** | Male | 300 (39.22) | 109 (38.38) | 216 (41.30) | 129 (47.08) | 0.111**\*\*** |  |
|  | Female | 465 (60.78) | 175 (61.62) | 307 (58.70) | 145 (52.92) |  |  |
| **Age group** | <5 | 240 (31.37) | 40 (14.08) | 51 (9.75) | 23 (8.39) | **<0.0001\*** | <**0.0001\*\*** |
|  | 5-9 | 93 (12.16) | 45 (15.85) | 75 (14.34) | 46 (16.79) | 0.189* |  |
|  | 10-14 | 78 (10.20) | 30 (10.56) | 86 (16.44) | 27 (9.85) | **0.003\*** |  |
|  | 15-24 | 164 (21.44) | 18 (6.33) | 66 (12.62) | 20 (7.30) | **< 0,0001\*** |  |
|  | 25-49 | 128 (16.73) | 59 (20.77) | 110 (21.03) | 72 (26.28) | **0.006\*** |  |
|  | >50 | 62 (8.10) | 92 (32.39) | 135 (25.81) | 86 (31.39) | **< 0,0001\*** |  |
| **Temperature (<sup>o</sup>C)** |  | 37.3 ± 0.95 | 37.4 ± 0.48 | 36.7 ± 0.64 | 37.5 ± 0.47 | **< 0,0001\*\*** |  |
| **Symptomatic (Fever)** |  | 229 (29.93) | 64 (22.54) | 78 (14.91) | 105 (38.32) | **< 0,0001\*\*** |  |
| **Asymptomatic (No fever)** |  | 536 (70.07) | 220 (77.46) | 445 (85.09) | 169 (61,68) |  |  |
| **Haemoglobin (g/dl)** | <5 | 10.79 ± 1.48 | 9.85 ± 1.10 | 11.81± 2.09 | 9.54 ± 0.91 | **< 0,0001\*** | **< 0,0001\*\*** |
|  | 5-9 | 11.2 ± 2.11 | 10.38 ± 1.04 | 12.26 ± 1.51 | 10.16 ± 1.33 | **< 0,0001\*** |  |
|  | 10-14 | 11.5 ± 2.05 | 10.93 ± 1.04 | 12.89 ± 1.53 | 10.59 ± 0.90 | **< 0,0001\*** |  |
|  | 15-24 | 12.24 ± 1.59 | 10.77 ± 1.29 | 12.76 ± 1.81 | 10.88 ± 1.98 | **< 0,0001\*** |  |
|  | 25-49 | 12.52 ± 1.88 | 12.22 ± 1.85 | 13.34 ± 2.18 | 11.44 ± 1.62 | **< 0,0001\*** |  |
|  | >50 | 12.3 ± 2.17 | 11.64 ± 1.66 | 12.95 ± 1.86 | 11.29 ± 1.87 | **< 0,0001\*** |  |
| **Anaemia** |  | 154 (20.13) | 190 (66.90) | 126 (24.09) | 186 (67.88) | **< 0,0001\*\*** |  |
| **Bed net use** |  | 519(67.84) | 160 (56.34) | 313 (59.85) | 148 (54.01) | **< 0,0001\*\*** |  |

ITNs, insecticide-treated nets. **\***Variation within age groups between villages; **\*\***variation across villages; Values in bold denote statistically significant differences between groups or villages; <sup>o</sup>C, degree Celsius; g/dl, gram per decilitre of blood.

### Prevalence of malaria in the study areas

HRP2-based RDTs yielded the highest positivity rates among the diagnostic methods across all sites, peaking at 52.92% (145/274) in the Mfou HD in 2025, with the lowest rate (23.66%, 181/765) recorded in urban Yaounde. Microscopic diagnosis revealed a similar trend, ranging from 20.65% (158/765) in urban Yaounde to 26.76% (76/284) in rural Monatele and 40.88% (112/274) in the Mfou HD in 2025. PCR detection of the Plasmodium 18S rRNA gene revealed a significant shift in the prevalence of malaria between urban and rural localities, with urban Yaounde having the lowest prevalence of 22.61% (173/765), and rural Mfou exhibiting the highest prevalence in 2023 (34.61%; 181/523), ahead of Monatele (29.58%; 84/284). The prevalence of malaria varied in the Mfou HD between 2023 and 2025, with a significant decline from 2023 (34.61%, 181/523) to 2025 (23.35%, 64/274) (Table 3).

**Table 3.**
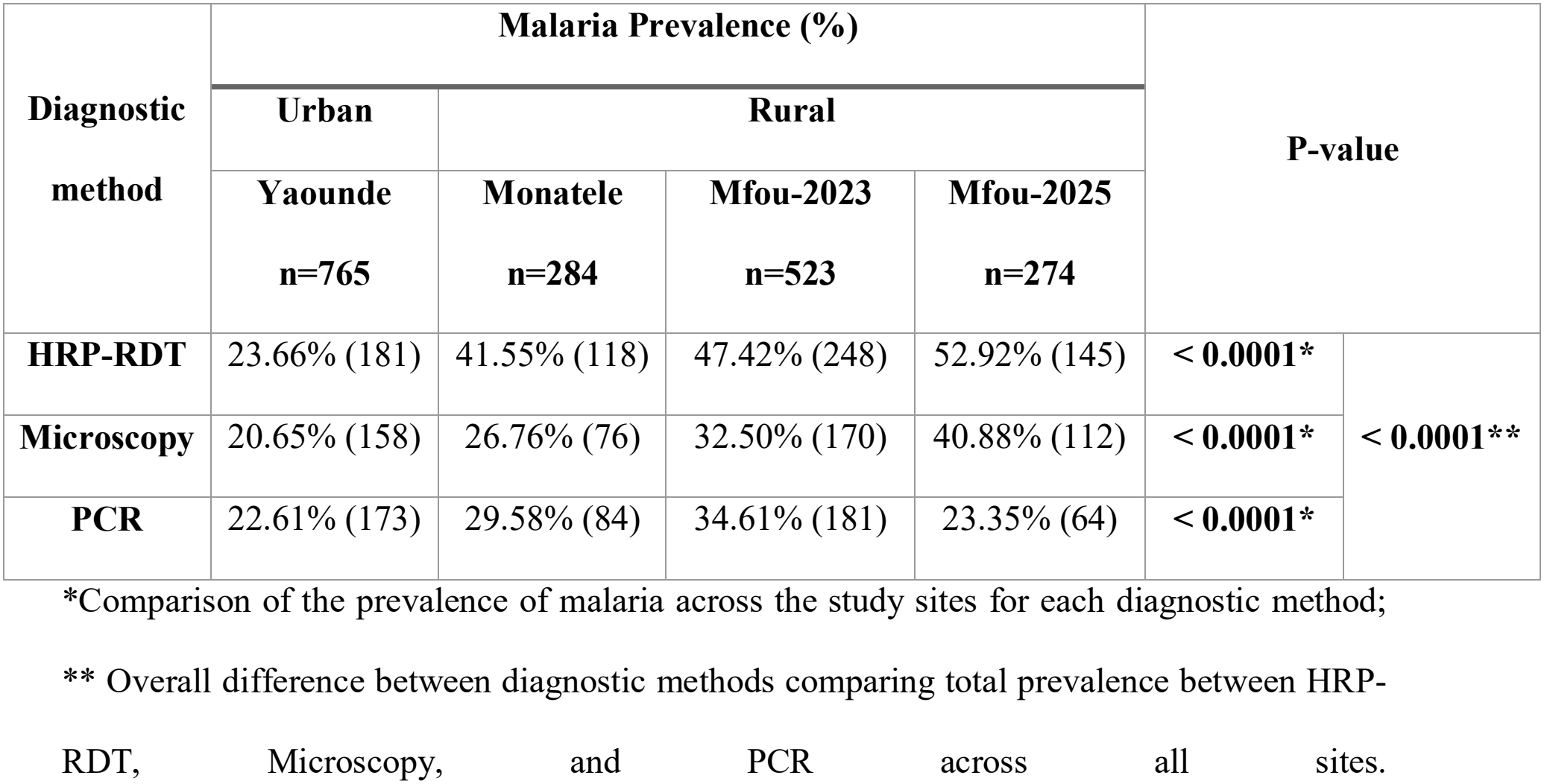
Prevalence of malaria following different diagnostic methods.

### Distribution of *Plasmodium* Species and Parasite Densities Across Study Sites

*P. falciparum* mono-infection was the predominant species across all sites, accounting for 84.8% to 93.4% of all positive cases. Yaounde exhibited the highest mean parasite density (PD) (34,370 parasites/µL for *P. falciparum* and 29,063 parasites/µL overall), while Mfou-2023 exhibited the lowest (2,547 parasites/µL) (Table 4). Single infections with *P. malariae* (0.9% - 7%) and *P. ovale* (0.0% - 2.4%) were rarely detected. *P. falciparum* and *P. malariae* double infections were present across all study sites (4% to 6.3%). Dual *P. falciparum* and *P. ovale* co-infections were detected exclusively in Mfou (1.8% in 2023 and 7.2% in 2025). A single triple species co-infection (*P. falciparum*, *P. malariae* and *P. ovale*) was recorded only in Mfou in the 2025 cohort (0.9%) (Table 4).

**Table 4.** Species distribution and mean parasite densities by microscopy. *Comparison of the distribution of Plasmodium species across the study sites; **Differences in Mean Parasite Density across the study sites; PD: Parasite density; SD: Standard deviation

| **Specie** | **Study areas** |  |  |  |  |  |  |  | ***P-values*** |  |
|  | **Yaounde** |  | **Monatele** |  | **Mfou-2023** |  | **Mfou-2025** |  |  |  |
|  | n (%) | Mean PD ± SD | n (%) | Mean PD ± SD | n (%) | Mean PD ± SD | n (%) | Mean PD ± SD |  |  |
|---|---|---|---|---|---|---|---|---|---|---|
| ***P. falciparum*** | 139 (87.97%) | 34369.96 ± 64785.92 | 71 (93.42%) | 6442.68 ± 11356.71 | 147 (86.47%) | 2741 ± 11622.57 | 95 (84.82%) | 7495.47 ± 28731.71 | 0.3358**\*** | **< 0.0001\*\*** |
| ***P. malariae*** | 11 (6.96%) | 1454.36 ± 1745.35 | 2 (2.63%) | 247.5 ± 146.37 | 6 (3.53%) | 1294.67 ± 1624.48 | 1 (0.89%) | 48 | 0.0692**\*** | 0.7031**\*\*** |
| ***P. ovale*** | 1 (0.63%) | 5451 | 0 | / | 4 (2.35%) | 446.25 ± 374.76 | 0 | / | 0.1436**\*** | **0.0013\*\*** |
| ***P. falciparum* + *P. malariae*** | 7 (4.43%) | 12826 ± 26968.42 | 3 (3.95%) | 1824 ± 1337.17 | 10 (5.88%) | 1454 ± 1207.55 | 7 (6.25%) | 5856.86 ± 5785.21 | 0.8407**\*** | 0.4231**\*\*** |
| ***P. falciparum* + *P. ovale*** | 0 | / | 0 | / | 3 (1.76%) | 2052 ± 1682.60 | 8 (7.15%) | 921.25 ± 1174.81 | **0.0003\*** | 0.2325**\*\*** |
| ***P. falciparum* + *P. malariae* + *P. ovale*** | 0 | / | 0 | / | 0 | / | 1 (0.89%) | 6208 | na | na |
| **Total** | **158** | **29063 ± 59827.54** | **76** | **5931.73 ± 10938.62** | **170** | **2547 ± 10877.43** | **112** | **6759.56 ± 26338.98** | **/** | / |

### Discrepancy between HRP-based RDTs and microscopy and validation of RDT-/MIC+ samples

A total of 32 RDT-/MIC+ discordant samples were found and submitted to differential molecular analysis to detect *P. falciparum* mono-infections necessary for *pfhrp2/3* gene deletion analysis. Among these, mono-infection of *P. falciparum* accounted for 72% (23/32), with 22% (7/32) non-falciparum mono-infections caused by *P. malariae* that do not naturally react in HRP2-based detection RDT. Mixed infections of *P. falciparum* with *P. malariae* were found in 6% (2/32). No case of *P. ovale* infection was found negative by RDT. *P. malariae* infections in RDT-/MIC+ samples were found in both urban and rural localities, including all four study sites, with three cases in urban Yaounde, one in Monatélé, two in Mfou in 2023 and one in Mfou in 2025. All *P. malariae* mono-infections were excluded from *pfhrp2/3* gene deletions because of no reactivity of *P. malariae* antigens to HRP2-based RDTs. PCR genotyping of *P. falciparum-infected* samples (25 in total) targeting the *pf18s-rRNA, pfmsp2,* and *pfcsp* genes successfully revealed 18 *P. falciparum* consensus samples according to the three targets. The remaining samples were excluded because of discrepancies in the detection of the three molecular targets, which could be due to the degradation of the initial gDNA extracts. The 18 RDT-/Mic+ confirmed samples originated from all sites and constituted the core material for screening and mapping of *pfhrp2/3* gene deletions in the Centre Cameroon region (Table 5).

**Table 5.** Species distribution among discordant RDT–/Mic+ samples and validation results for pfhrp2/3 gene deletion analysis.

| **Study site** | **Discordant RDT-/Mic+ samples** | ***Plasmodium* species distribution (Mic+)** |  |  | ***P. falciparum gene integrity analysis by PCR (n=25)*** |  |
|  |  | ***Pf*** | ***Pm*** | ***Pf* + *Pm*** | ***Submicroscopic Pf\**** | **Confirmed *Pf\*\**** |
|---|---|---|---|---|---|---|
| Yaounde | 11 | 7 | 3 | 1 | 3 | 5 |
| Monatele | 5 | 4 | 1 | 0 | 1 | 3 |
| Mfou-2023 | 12 | 10 | 2 | 0 | 2 | 8 |
| Mfou-2025 | 4 | 2 | 1 | 1 | 1 | 2 |
| Total | 32 | 23 | 7 | 2 | 7 | 18 |

\*Excluded from *pfhrp2/3* genes deletion analysis, \*\*included in *phrp2/3* gene deletion analysis, Pf*: P. falciparum; Pm: P. malariae; Pf + Pm*: mixed infections of *P. falciparum* and *P. malariae;* Mic–: microscopy negative; Mic+: microscopy positive.

A total of 25 samples harbouring *P. falciparum* (either as mono-infections or in mixed matrices) were eligible for downstream molecular processing. Out of these, PCR amplification of the *pf18s-rRNA, pfmsp2,* and *pfcsp* genes successfully confirmed *P. falciparum* parasites in 18 isolates, from Yaounde (n = 5), Monatele (n = 3), Mfou-2023 (n = 8), and Mfou-2025 (n = 2). These 18 highly characterised and molecularly verified isolates formed the definitive group used for subsequent *pfhrp2* and *pfhrp3* genomic deletion mapping (Table 5).

### Distribution of *pfhrp2* and *pfhrp3* gene deletions

Overall, eighteen RDT-/Mic+ cases were identified among the 502 PCR-confirmed *P. falciparum* infections. Dual *pfhrp2/pfhrp3* gene deletion prevalence was 3.39% (17/502), below the recommended WHO 5% threshold for RDT intervention policy (Figure 3). Analysis of *pfhrp2* and *pfhrp3* gene deletions revealed an overall prevalence of 3.59% (18/502) across the sites. A different distribution pattern was found between urban Yaounde and the rural localities, with deletions varying between sites (Table 6). *pfhrp2* exon 2 deletions prevalence ranged from 2.31% (4/173) in urban Yaounde to 4.42% (8/181) in Mfou HD in 2023. A similar trend was found in rural Monatele HD (3.57%, 3/84) and in Mfou HD (3.13%, 2/64) in 2025. It is worth noting that the prevalence of this exon 2 locus varied in Mfou HD between 2023 and 2025, with no significant differences. Deletions of *pfhrp2* exon 2 expanded to intronic and flanking regions, with good structural concordance between urban Yaounde and the rural localities, independent of the year of sample collection. Exon 1-2 was found more frequently deleted in urban Yaounde (2.89%, 5/173) than in the rural localities, where its prevalence ranged between 1.19-1.65%. Among the flanking regions of the *pfhrp2* gene, Mal7P1.230 (upstream region) and Mal7P1.228 (downstream region) revealed similar deletion frequencies between the sites (Tables 6 and 7).

**Figure 3:**
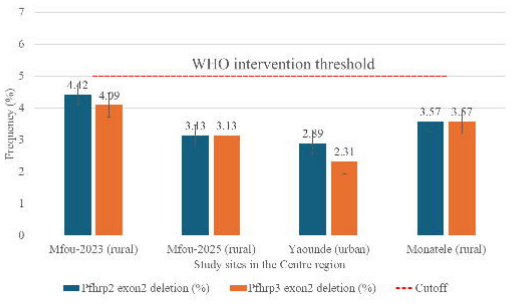
Frequencies of *pfhrp2* and *pfhrp3* exon-2 locus deletions across study sites in the Centre Region, Cameroon. WHO 5% hrp2/hrp3 dual deletion threshold for policy intervention is represented by the interrupted red line.

**Table 6.**
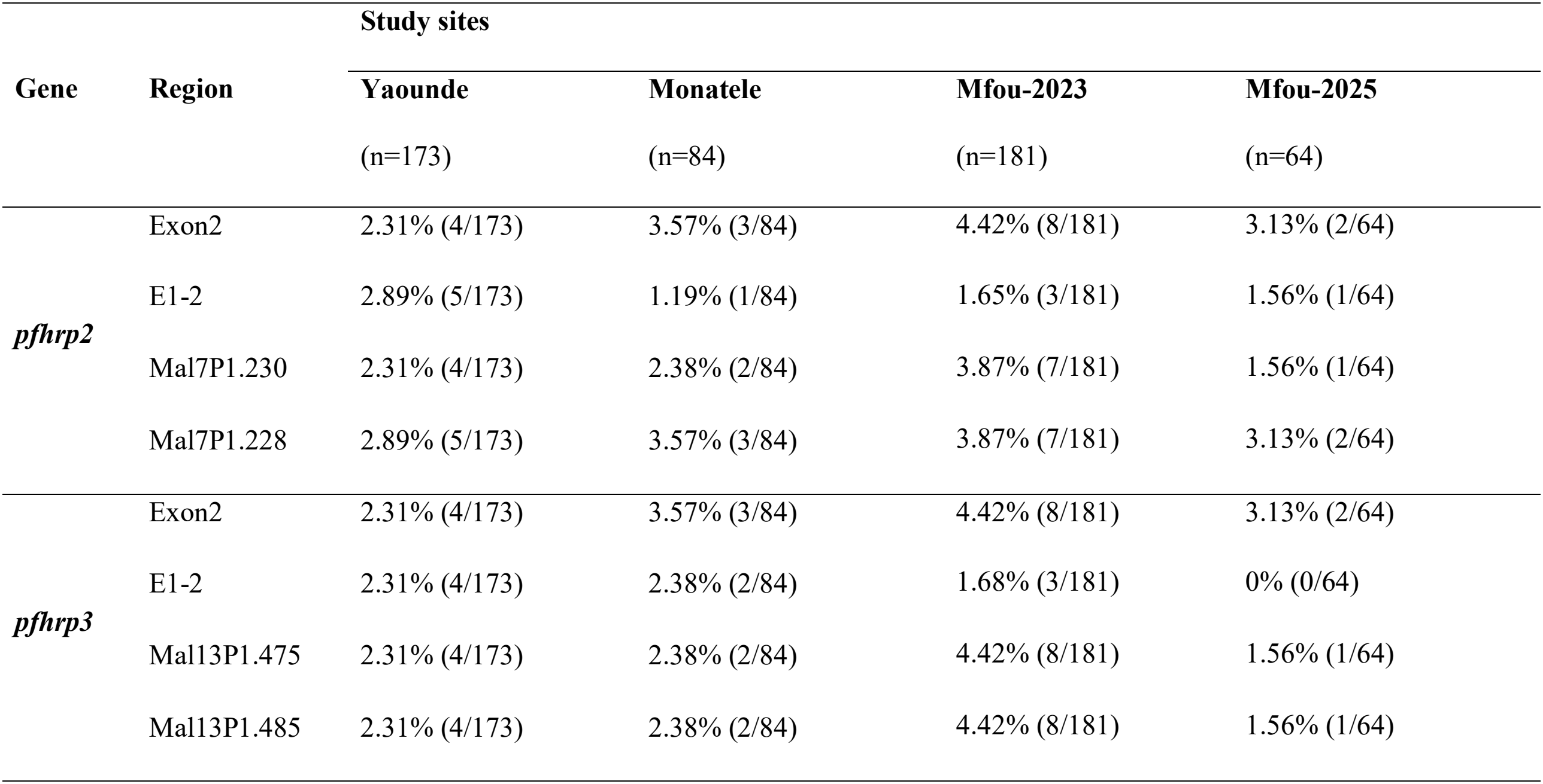
Distribution of *pfhrp2*/*3* exon2, intronic, and flanking region deletions across study sites in the Centre region, Cameroon.

| **Gene** | **Region** | **Study sites** |  |  |  |
|  |  | **Yaounde**<br>(n=173) | **Monatele**<br>(n=84) | **Mfou-2023**<br>(n=181) | **Mfou-2025**<br>(n=64) |
|---|---|---|---|---|---|
| ***pfhrp2*** | Exon2 | 2.31% (4/173) | 3.57% (3/84) | 4.42% (8/181) | 3.13% (2/64) |
|  | E1-2 | 2.89% (5/173) | 1.19% (1/84) | 1.65% (3/181) | 1.56% (1/64) |
|  | Mal7P1.230 | 2.31% (4/173) | 2.38% (2/84) | 3.87% (7/181) | 1.56% (1/64) |
|  | Mal7P1.228 | 2.89% (5/173) | 3.57% (3/84) | 3.87% (7/181) | 3.13% (2/64) |
| ***pfhrp3*** | Exon2 | 2.31% (4/173) | 3.57% (3/84) | 4.42% (8/181) | 3.13% (2/64) |
|  | E1-2 | 2.31% (4/173) | 2.38% (2/84) | 1.68% (3/181) | 0% (0/64) |
|  | Mal13P1.475 | 2.31% (4/173) | 2.38% (2/84) | 4.42% (8/181) | 1.56% (1/64) |
|  | Mal13P1.485 | 2.31% (4/173) | 2.38% (2/84) | 4.42% (8/181) | 1.56% (1/64) |

**Table 7:** Genomic deletion patterns across *pfhrp2/3* loci in RDT-/Mic+ discordant samples according to study site.

| **Sample source** | **Sample ID** | **HRP2-based** | **Microscopy** | **Parasite** | ***pf18s rRNA*** | ***pfmsp2*** | ***pfcsp*** | ***pfhrp2*** |  |  |  | ***Pfhrp3*** |  |  |  |
|  |  |  |  |  |  |  |  | **Exon2** | **Exon1-2** | **MAL7P1-230_Up** | **MAL7P1-228_Dw** | **Exon2** | **Exon1-2** | **MAL13P1-475_Up** | **MAL13P1-485_Dw** |
|---|---|---|---|---|---|---|---|---|---|---|---|---|---|---|---|
| **Lab. strains** | 3D7 | na | + | 150000 | + | + | + | + | + | + | + | + | + | + | + |
|  | Dd2 | na | + | 100000 | + | + | + | - | - | - | - | + | + | + | + |
| **Yaounde** | WE-007 | - | + | 2129 | + | + | + | + | - | + | - | + | + | + | + |
|  | WO-102 | - | + | 3740 | + | + | + | - | - | - | - | - | - | - | - |
|  | WO-127 | - | + | 120 | + | + | + | - | - | - | - | - | - | - | - |
|  | WO-116 | - | + | 63 | + | + | + | - | - | - | - | - | - | - | - |
|  | WO-138 | - | + | 774 | + | + | + | - | - | - | - | - | - | - | - |
| **Monatélé** | KE-038 | - | + | 368 | + | + | + | - | + | + | - | - | - | - | - |
|  | KL-075 | - | + | 78 | + | + | + | - | + | - | - | - | + | + | + |
|  | KO-049 | - | + | 48 | + | + | + | - | - | - | - | - | - | - | - |
| **Mfou-2023** | LO-022 | - | + | 240 | + | + | + | - | + | - | - | - | + | - | - |
|  | ND-015 | - | + | 223 | + | + | + | - | + | - | - | - | + | - | - |
|  | ND-046 | - | + | 218 | + | + | + | - | + | - | - | - | + | - | - |
|  | ND-054 | - | + | 476 | + | + | + | - | + | + | - | - | + | - | - |
|  | NA-038 | - | + | 63 | + | + | + | - | - | - | - | - | - | - | - |
|  | NA-045 | - | + | 141 | + | + | + | - | - | - | - | - | - | - | - |
|  | NA-087 | - | + | 155 | + | + | + | - | - | - | - | - | - | - | - |
|  | NK-088 | - | + | 479 | + | + | + | - | + | - | + | - | + | - | - |
| **Mfou-2025** | ME-013 | - | + | 95 | + | + | + | - | - | + | - | - | + | + | + |
|  | ME-023 | - | + | 32 | + | + | + | - | + | - | - | - | + | - | - |

*Pfhrp3* exon 2 deletions correlated with those of *pfhrp2* exon 2 gene, with an overall prevalence of 3.19% (16/502) across the sites. A deletion trend was observed between urban Yaounde HDs and the rural localities of Mfou HD and Monatele HD. Deletions of *pfhrp3* exon 2 ranged from 2.31- 4.42% across all sites. Rural Mfou HD showed the highest deletion prevalence (4.42%) in 2023, followed by Monatele HD (3.57%) and Mfou HD (3.13%) in 2025, while urban Yaounde had the lowest (2.31%) prevalence for the deletions of this locus. Tracking of *pfhrp3* exon 1-2 deletions within the Mfou HD revealed a decrease between 2023 (1.68%, 3/181) and 2025 (0%, 0/64). Deletion prevalence was similar across the Mal13P1.475 (upstream) and Mal13P1.485 (downstream) flanking regions (Table 6). The presence of deletions in both urban and rural localities support the need for continuous surveillance and targeted follow-up of the structural stability of these genes across the study sites.

The prevalence of deletion is represented in percentage (%) with frequencies in brackets; E1-2 denotes the intronic region between exon1 and exon2; Mal7P1.230 and Mal7P1.228 represent the flanking (upstream and downstream) regions for the *pfhrp2* gene; Mal13P1.475 and Mal13P1.485 represent the flanking (upstream and downstream) regions for the *pfhrp3* gene. n: the frequency of *pf18s*-PCR+ samples in the study area.

### *Pfhrp2/3* exon 2 deletions are positively associated with deletions in intronic and flanking regions

Univariate logistic regression applying Firth’s penalization revealed a strong, near-significant trend of association between *pfhrp2* exon 2 deletion and flanking region deletions (P = 0.053). Deletion of *pfhrp2* exon 2 was associated with concurrent deletions in the exon 1-2 region (OR = 1.24, 95% CI: 0.07-21.61), the upstream flanking region MAL7P1.230 (OR = 22.14, 95% CI: 0.73-669.45), and the downstream flanking region MAL7P1.228 (OR = 11.67, 95% CI: 0.45-303.48). Given the width of these confidence intervals, these results suggest rather than establish that exon 2 deletion is part of a broader structural loss across the *pfhrp2* locus.

Similarly, univariate logistic regression applying Firth’s penalization was used to assess whether deletion of *pfhrp3* exon 2 was associated with deletions in other regions of the gene. *pfhrp3* exon 2 deletion was significantly associated with the predicted variables (P=0.03). The odds ratio for exon 2 versus the exon 1-2 region was 7.82 (95% CI: 0.30-205.34), indicating a strong positive association comparable to that observed for *pfhrp2*. Deletions in the flanking regions also showed strong associations with exon 2 deletions, with a similar OR = 43.40 (95% CI: 1.44-1312.12) both for MAL13P1.475 and MAL13P1.485. These results indicate that exon 2 deletion within *pfhrp3* is part of a broader pattern of structural loss across the locus, reinforcing its role in HRP2-based RDT detection failure.

### Molecular evidence linking *pfhrp2/3* gene deletions to false-negative HRP-RDTs and HRP-RDT performance

Significant differences in genomic deletion patterns were found between discordant (RDT-/Mic+) and concordant (RDT+/Mic+) samples. Gene deletion patterns across *pfhrp2/3* loci in discordant and control samples are respectively shown in Table 7 and Table 8. The RDT–/Mic+ discordant samples showed significantly lower parasite densities than the RDT+/Mic+ control group (P < 0.0001), with average levels of 524.55p/µl and 29211.7p/µl, respectively. Lower parasite loads are likely associated with reduced HRP2 antigen concentrations, which may contribute to RDT false-negative results, especially in clinical *P. falciparum* carrying partial or total structural genomic deletions in the *pfhrp2/3* genes. In contrast, the RDT+/Mic+ control group showed higher parasite density values, consistent with increased HRP2 antigen levels that likely correlate with strong RDT positivity.

**Table 8:** Genomic deletion patterns across *pfhrp2/3* loci in selected RDT+/Mic+ control samples according to study site.

| **Sample source** | **Sample ID** | **HRP2-based RDT** | **Microscopy** | **Parasite density (p/ul)** | ***pf18s rRNA*** | ***pfmsp2*** | ***pfcsp*** | ***pfhrp2*** |  |  |  | ***Pfhrp3*** |  |  |  |
|  |  |  |  |  |  |  |  | **Exon2** | **Exon 1-2** | **MAL7P1-230_Up** | **MAL7P1-228_Dw** | **Exon2** | **Exon1-2** | **MAL13P1-475_Up** | **MAL13P1-485_Dw** |
|---|---|---|---|---|---|---|---|---|---|---|---|---|---|---|---|
| **Selected *P. falciparum* control samples** | MO-003 | + | + | 850 | + | + | + | + | + | - | - | + | + | + | - |
|  | MO-006 | + | + | 12000 | + | + | + | + | + | - | + | + | + | - | + |
|  | MO-007 | + | + | 15000 | + | + | + | + | + | + | + | + | + | + | + |
|  | MO-010 | + | + | 240 | + | + | + | - | - | + | - | + | + | + | + |
|  | MO-011 | + | + | 1200 | + | + | + | + | + | + | + | + | + | + | + |
|  | MO-014 | + | + | 1500 | + | + | + | + | + | + | + | + | + | + | - |
|  | MO-015 | + | + | 10000 | + | + | + | + | + | + | + | + | + | + | + |
|  | MO-017 | + | + | 25000 | + | + | + | + | + | + | + | + | + | + | + |
|  | ME-019 | + | + | 25680 | + | + | + | + | + | + | + | + | + | + | + |
|  | ME-029 | + | + | 200000 | + | + | + | + | + | - | + | + | + | + | - |
|  | MF-003 | + | + | 2500 | + | + | + | + | + | + | + | + | + | + | + |
|  | MF-004 | + | + | 25450 | + | + | + | + | + | + | + | + | + | + | + |
|  | KI1-031 | + | + | 16800 | + | + | + | + | + | + | + | + | + | + | + |
|  | KI1-032 | + | + | 16800 | + | + | + | + | + | + | + | + | + | + | - |
|  | KI1-059 | + | + | 20830 | + | + | + | + | + | - | - | - | - | - | - |
|  | NK-011 | + | + | 55333 | + | + | + | + | - | + | - | + | + | + | + |
|  | NK-044 | + | + | 5333 | + | + | + | + | + | - | - | + | + | + | + |
|  | MV-029 | + | + | 10118 | + | + | + | + | + | + | + | + | + | + | + |
|  | ND-095 | + | + | 4400 | + | + | + | + | + | - | + | - | + | - | + |
|  | NA-051 | + | + | 135200 | + | + | + | + | + | + | + | + | + | + | + |

In the *pfhrp2* exon 2 region, deletion frequency reached 94.44% (17/18) in the discordant group compared with 5% (1/20) in the concordant controls. This increased deletion frequency may suggest that the *pfhrp2* exon 2 locus is absent or structurally compromised in most discordant isolates. A similar trend was observed in the *pfhrp2* exon 1-2 region, where deletions occurred in 55.56% (10/18) of discordant samples versus 10% (2/20) of controls. This divergence extended to the *pfhrp2* flanking regions, where deletions at MAL7P1.230 and MAL7P1.228 were detected in 77.78% (14/18) and 94.44% (17/18) of RDT-/Mic+ isolates, respectively, but were significantly lower in the RDT+/Mic+ group. These data show that *pfhrp2* region deletions are concentrated in the discordant group rather than distributed at random, suggesting a molecular association between *pfhrp2* structural deletions and RDT detection failure (Figure 4A).

**Figure 4.**
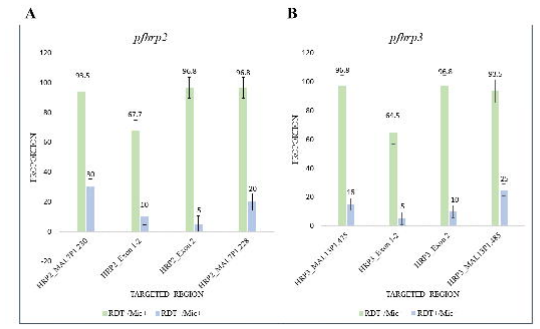
Comparative distribution of *pfhrp2*/*3* gene deletions between RDT-/Microscopy+ and RDT+/Microscopy+ groups.

Parallel analyses of the *pfhrp3* exon2 locus showed a consistent pattern between the discordant and control groups (Figure 4B). Within the RDT-/Mic+ discordant group, *pfhrp3* Exon2 deletions were found in 94.44% (17/18) of samples, compared with 10% (2/20) in the concordant control group. Deletions in the adjacent *pfhrp3* exon 1–2 region occurred in 50% (9/18) of discordant samples versus 5% (1/20) of controls. This pattern was mirrored in the MAL13P1.475 and MAL13P1.485 flanking regions, where deletions affected 83.33% (15/18) in both regions of RDT–/Mic+ isolates, with a drop to 15% (3/20) and 25% (5/20) in the concordant group. This increased presence of *pfhrp3* deletions at the flanking regions of some concordant samples may suggest background genomic variability, although the increased prevalence in discordant isolates may indicate a strong association with diagnostic failure. These results confirm that extensive structural deletions across the *pfhrp3* locus, similar to *pfhrp2*, are strongly associated with RDT failure in the study localities in Centre Cameroon regions. Although pfHRP3 contributes less to RDT detection than pfHRP2, its deletion reinforces the overall loss of Pfhrp-based antigenicity in malaria-infected patients.

## DISCUSSION

The reliability of *Plasmodium* rapid diagnostic testing is undermined by reduced sensitivity at low parasite densities and the emergence of *P. falciparum* strains carrying deletions in *pfhrp2* and/or *pfhrp3* genes, resulting in reduced production of HRP2/HRP3 antigens targeted by the tests and the occurrence of false negative diagnostic results. The current study evaluated the presence, prevalence, and spatial distribution of *pfhrp2/3* gene deletions across urban and rural malaria transmission areas in the Centre region of Cameroon. Our study population exhibited a different shift in malaria symptom distribution across the urban Yaounde HDs and the rural communities of the Mfou and Monatele HDs, reflecting the initial study design during which hospital-based surveys in Yaounde HDs provided most febrile patients, while asymptomatic malaria patients were primarily targeted during community-based surveys in Mfou HD. Malaria control strategies appeared to be effective in the rural Mfou HD, where malaria prevalence has dropped significantly over time from 77.2% in 2014[57] to 34.61% in 2023, and further down to 23.35% in 2025 as reported in this study. This steady decline shows that sustained interventions are successfully reducing transmission in this endemic area. However, malaria vector control efforts through bed net distribution remain lower in the rural communities of Mfou HD and Monatele HD compared with urban areas of Yaounde, where more than two thirds of the population is covered. In contrast, only about half of the rural population has access to nets. This gap shows that stronger efforts are needed to improve protection in rural settings and sustain the recent decline observed in malaria burden in these areas. The discordant RDT-/Mic+ results observed in this study show that diagnostic failures are not driven solely by *P. falciparum pfhrp2/3* genetic deletions. A portion of these cases involved mono-infections with *P. malariae*, while others were mixed infections of *P. falciparum* and *P. malariae*. These non-*falciparum* and polymicrobial profiles likely explain a substantial share of false-negative RDT outcomes, independent of *pfhrp2/3* deletion status. In our study sites, *pfhrp2* and *pfhrp3* dual deletions showed an overall prevalence of 3.39%, with a different distribution pattern between urban and rural localities in Centre region of Cameroon. This relatively low and uniform prevalence ranged below the WHO-recommended intervention threshold, and it further supports the continued use of HRP2 based RDTs in this region. Integration of RDT+/Mic+ control samples into the molecular analysis showed that false negative RDT outcomes are most likely when both *pfhrp2* and *pfhrp3* loci are deleted. The dual deletion prevalence we observed is higher than the 2.4% reported from high transmission settings in South West Cameroon[43], suggesting a localized variation in *pfhrp2/3* gene deletion dynamics. This variation mirrors broader regional patterns in Central and West Africa, where Cameroon represents a transitional zone with neighbouring Gabon and the Republic of Congo reporting very low deletion prevalence (≤1%). Similar studies from Nigeria, a high-burden and high-impact country showed an established dual-deletion prevalence of 1.6%[58]. Historical data from Mount Cameroon further indicate that 2.2% of *pfhrp2/3* Exon2 deletions directly corresponded to false-negative RDT results[59]. The findings support that *pfhrp2/3*-deleted parasites are unevenly distributed across ecological zones, with higher transmission intensity favouring their selection and clonal expansion. The results showed that both genetic deletions and species-mixed infections likely contribute to RDT failures, underscoring the need for strengthened molecular surveillance and improved diagnostic strategies in endemic regions. Asymptomatic and sub microscopic infections, which are common in Cameroonian populations, also served as silent reservoirs for parasites carrying *pfhrp2/3* gene deletions. In fact, because *pfhrp2* deletions were strongly associated with asymptomatic parasitaemia, individuals without symptoms may unknowingly harbour and transmit RDT invisible strains as reported previously[60]. This poses a particular risk in densely populated urban centres such as the Yaounde HDs, where high human mobility and crowding could accelerate the spread of deletion mutants once introduced.

Despite the low prevalence of *pfhrp2/3* dual deletions, molecular analyses of clinical samples from the Centre Cameroon region revealed that these deletions extend beyond Exon2 in both genes and include loss of adjacent intronic and flanking regions. This pattern aligns with recent genomic evidence indicating that *pfhrp2/3* gene deletions arise from large macro-chromosomal rearrangements rather than small and targeted mutations[41,44,61]. In fact, a comprehensive high-resolution analysis of more than 19,000 *P. falciparum* genomes from public Illumina whole-genome databases demonstrated that *pfhrp2* deletions commonly result from chromosomal breakage followed by telomere healing, a process that removes downstream regulatory and structural elements[41]. Similarly, *pfhrp3* deletions are largely driven by inter-chromosomal segmental duplication and translocation between chromosomes 11 and 13, leading to excision of extensive genomic segments beyond the coding region[41]. Because these rearrangements eliminate critical introns and upstream regulatory sequences required for proper gene expression, the resulting structural loss may likely produce irreversible knockout of HRP2/HRP3 protein production, reflecting the biological hypotheses behind false-negative HRP2-based RDT results being documented in Cameroon and other malaria-endemic countries[43], which complements our earlier findings that both *pfhrp2/3* deletions and mixed-species infections contribute to diagnostic failures. A strong predictive association existed between deletions in *pfhrp2/3* Exon2 and concurrent loss of the exon 1-2 region as well as the downstream and upstream flanking regions for both genes. This pattern likely suggests that Exon2 deletion is part of a broader structural loss across the *pfhrp2/3* loci and rather than an isolated structural event. Hence, continued molecular surveillance, including assessment of flanking regions in *pfhrp2/3* exon2 loci is essential[43,62]. An adoption of multi epitope diagnostic approaches, including integrated HRP2/pLDH RDTs, could strengthen case detection, protect patient care, and guide policy decisions that ensure reliable malaria diagnosis across the Centre Region of Cameroon as the region advances toward integrated parasite genomic surveillance using efficient multiplex sequencing tools that extend beyond diagnostic markers to include drug resistance targets and antigen diversity loci.

## LIMITATIONS

This study was restricted to the Centre Region of Cameroon, used a cross-sectional design, and relied on WHO targeted PCR protocol without whole-genome sequencing, so mixed infections may have been underestimated. Future studies should use longitudinal, multi-regional sampling with whole-genome sequencing to address these gaps.

## CONCLUSION

Malaria infections in the Centre Region of Cameroon are predominantly caused by *P. falciparum*, with site prevalence exceeding the current national average. Dual *pfhrp2/pfhrp3* deletion prevalence remains below the WHO policy-change threshold in this region, supporting NMCP recommendations to maintain HRP2-based RDTs for routine diagnosis while reinforcing molecular surveillance across all endemic zones. The results supported the correlation between deletions in *pfhrp2/3* exon 2 and concurrent loss of the exon 1-2 region as well as the downstream and upstream flanking regions for both genes. In addition to genetic deletions, species-mixed infections may likely contribute to HRP-based RDT failures among malaria patients. Continued monitoring of suspected false-negative HRP2-based RDTs, particularly in rural communities, could help in detecting any rise toward the WHO action threshold and ensure timely preparedness for alternative diagnostic strategies should deletion prevalence increase.

## Data Availability

All data generated or analysed during this study are included in this article and its supplementary information files.

## Acknowledgements

The authors extend their sincere gratitude to the community members of Mfou and Monatele, as well as the participants from the Yaoundé Health Districts, for agreeing to take part in this study.

## Authors’ Contributions

**JLTK:** Investigation, Methodology, Data curation, Data analysis, Writing – original draft; **FAB:** Investigation, Methodology, Data curation; **HAA:** Investigation, Methodology, Data curation; **AJRH**: Methodology, investigation; **LFE:** Investigation, Methodology; **RNT:** Conceptualization, Methodology, Investigation, Funding acquisition; **PG:** Investigation, Methodology; **RM:** Methodology, Investigation, Supervision; **FN:** Funding acquisition; **LN:** Funding acquisition; **VBP:** Funding acquisition, Supervision; **WFM:** Project administration, Supervision; **RGL:** Project administration, Supervision; **SMG**: methodology, Project administration, Supervision; **LA:** Project administration, Supervision; **LAE:** Conceptualization, Methodology, Funding acquisition, Supervision; **JDB:** Conceptualization, Project administration, Funding acquisition, Supervision; **WLH:** Conceptualization, Methodology, Investigation, Funding acquisition, Supervision; **FZ:** Conceptualization, Methodology, Investigation, Data curation, Validation, Data analysis, Project administration, Funding acquisition, Supervision, Writing original draft. All authors reviewed and edited the final manuscript.

## Funding

This study was supported by the Gates Foundation (grants INV-069387 and INV-071704) and the EDCTP2 programme under grant number CSA2020NoE 3100. The funders had no role in study design, data collection and analysis, decision to publish, or preparation for the manuscript.

## Ethics approval and consent to participate

Ethical approvals for this study were obtained from the Regional Research Ethics Committee for Human Health of the Centre Region of Cameroon (Ref: CE-N°092700/CRERSHCe/2022) in 2022 and the Cameroon National Ethics Committee for Human Health Research (CNERSH) (Ref: 2025/01/1768/EC/CNERSH/SP) in 2025. Administrative authorizations were granted by the competent local authorities within the Centre Region of Cameroon. Participation in the study was strictly voluntary. Written informed consent was obtained from all adult participants, and written informed consent from parents or legal guardians along with participant assent was obtained for all minors prior to enrolment. Febrile participants were managed free of charge with paracetamol, and those testing positive for malaria received artemether–lumefantrine (Coartem®) in accordance with national treatment guidelines. In addition, participants diagnosed with anaemia received a 30-day course of iron supplementation (Apfer® or iron syrup for children), and severe or critical anaemia cases were promptly referred to the nearest health facility for standard care and follow-up.

## Consent for publication

Not applicable

## Competing interests

The authors declare no competing interests.

## Notes

### Competing Interest Statement

The authors have declared no competing interest.

### Author Declarations

Ethical approvals for this study were obtained from the Regional Research Ethics Committee for Human Health of the Centre Region of Cameroon (CE-N092700/CRERSHCe/2022) in 2022 and the Cameroon National Ethics Committee for Human Health Research (CNERSH) (2025/01/1768/EC/CNERSH/SP) in 2025. Administrative authorizations were granted by the competent local authorities within the Centre Region of Cameroon. Participation in the study was strictly voluntary. Written informed consent was obtained from all adult participants, and written informed consent from parents or legal guardians along with participant assent was obtained for all minors prior to enrolment.

